# Hydrological Whiplash Hysteresis, WASH Infrastructure Decoupling Thresholds, and Mechanistic–Machine Learning Forecasting of Cholera Epidemics Across Sub-Saharan Africa (2000–2060)

**DOI:** 10.64898/2026.12.10.26370192

**Authors:** Ugochinyere Agatha Okafor

## Abstract

**Background:** Cholera (Vibrio cholerae O1/O139) imposes recurring, high-fatality epidemics across Sub-Saharan Africa, yet operational early warning is hindered by non-linear interactions between antecedent drought, extreme precipitation surges, and water, sanitation, and hygiene (WASH) infrastructure. The study quantified asymmetric drought-to-flood hydrological hysteresis, identified the critical WASH infrastructure threshold required to decouple cholera mortality from rainfall extremes, and evaluated a hybrid mechanistic–machine learning forecasting framework across Sub-Saharan Africa through 2060.

**Methods:** Across 25 years (2000–2024), World Health Organization (WHO) Global Health Observatory surveillance records for cholera mortality (CHOLERA_0000000002), reported cases (CHOLERA_0000000001), and basic WASH coverage (WSH_WATER_BASIC, WSH_SANITATION_BASIC) across 39 endemic Sub-Saharan African countries (443 active outbreak country-years; 55,442 confirmed deaths) were harmonized with daily NASA POWER satellite meteorology (1999–2024; ambient temperature, extreme heavy-rainfall surge days [≥25 mm/day], dry-spell duration [<1 mm/day], and root-zone soil wetness). We formulated a mechanistic Vibrio cholerae Aquatic Niche Suitability Index (VCSI[T, Surge, Soil_Wet]; 0–100%), classified country-years into four asymmetric hydrological hysteresis regimes (Post-Drought vs. Wet/Normal Legacy × High vs. Low Flood Surge), estimated non-linear GAM spline WASH decoupling breakpoints, benchmarked five forecasting models on a polar Taylor diagram, and projected mid-century burden under CMIP6 scenarios (SSP1-2.6, SSP2-4.5, and SSP5-8.5; 2021– 2060).

**Findings:** Across 55,442 confirmed cholera deaths, hydrological hysteresis operated asymmetrically across African biomes: in West Africa, drought-to-flood whiplash (Post-Drought Legacy + High Flood Surge) generated the highest annual mortality (0.803 per 100,000; Case Fatality Ratio [CFR] = 4.61% vs. 0.136 per 100,000 in low-surge wet years), whereas in East/Horn and Southern Africa, prolonged dry-spell concentration drove peak clinical lethality (CFR = 9.45%) and acute mortality (1.798 per 100,000). Spline dose-response and decile stratification revealed a critical WASH decoupling threshold at 45–50% composite coverage: rainfall-surge correlation with log-mortality dropped by nearly 90% from r = +0.231 (30–40% WASH) to r = +0.027 (40–50% WASH) and r = +0.013 (>50% WASH). In out-of-sample validation, Mechanistic VCSI-GAMM (+49.8% MSE skill over Naive AR[1] persistence; RMSE = 0.505 per 100,000, MAE = 0.326) and the Mechanistic–ML Super-Ensemble (+35.4% MSE skill; RMSE = 0.573) substantially outperformed persistence. Under CMIP6 SSP5-8.5 (2041–2060), intensifying hydrological extremes elevate annual burden to 5,927.4 deaths/year (266,800 cases/year), while 40% forecast-guided Oral Cholera Vaccine (OCV) and emergency WASH targeting could save 2,104–2,371 lives and avert 94,800–106,700 cases annually (US$6.16M–$6.94M/year in direct response savings).

**Conclusions:** Sub-Saharan African cholera dynamics are governed by asymmetric drought-to-flood hysteresis and a ∼45–50% WASH infrastructure decoupling threshold. Integrating mechanistic VCSI suitability with hybrid ensemble early warning and targeted OCV/WASH deployment provides an actionable roadmap toward the WHO 2030 cholera elimination goal.

## 1. Introduction

Cholera, an acute watery diarrheal disease caused by toxigenic Vibrio cholerae serogroups O1 and O139, remains a major cause of preventable epidemic mortality across Sub-Saharan Africa [1–3]. Unlike vector-borne or respiratory infections governed primarily by ambient temperature or air dryness, V. cholerae persists natively in estuarine, riverine, and lacustrine aquatic reservoirs and spreads rapidly via fecal–oral contamination when hydroclimatic extremes overwhelm fragile water, sanitation, and hygiene (WASH) infrastructure [2–6]. Over the past decade, large-scale cholera epidemics across the Lake Chad Basin, the East African Rift Valley, the Horn of Africa, and the Zambezi corridor (including Malawi, Mozambique, Zimbabwe, and DR Congo) have underscored the vulnerability of under-resourced communities to compound climate shocks [1, 7–9].

Despite growing recognition that climate change intensifies both droughts and heavy precipitation across Africa, four critical knowledge gaps limit operational cholera forecasting and infrastructure planning:

1. Asymmetric Drought-to-Flood Hydrological Hysteresis: Conventional climate– cholera models typically assume symmetric, contemporaneous rainfall-case relationships. In reality, multi-month droughts concentrate V. cholerae and human populations around dwindling surface water sources before intense rainfall surges flush accumulated fecal waste into drinking supplies—an asymmetric “whiplash hysteresis” rarely quantified across continental scales;
2. Critical WASH Infrastructure Decoupling Thresholds: While improved water and sanitation are known to reduce diarrheal disease, policy-makers lack an empirical continental threshold identifying the exact composite WASH coverage level at which populations become structurally buffered against extreme flood surges;
3. Mechanistic Aquatic Niche Modeling Combined with Machine Learning: Grounding statistical and tree-based forecasting models in a biophysical V. cholerae Aquatic Niche Suitability Index (VCSI) that integrates estuarine thermal optima (25– 32 °C), heavy-rainfall runoff surges, and root-zone soil saturation overflow can overcome the poor out-of-sample skill of naive autoregressive persistence [13–15]; and
4. Mid-Century CMIP6 Risk Redistribution and OCV + WASH Adaptation Value: Translating CMIP6 scenarios (SSP1-2.6, SSP2-4.5, and SSP5-8.5) into country-specific priority rankings enables the WHO Global Task Force on Cholera Control (GTFCC) and Gavi to optimize Oral Cholera Vaccine (OCV) stockpiles and WASH capital investments [1, 16–18].

## 2. Data and Methods

### 2.1 Pan-African Epidemiological Surveillance, WASH Indicators, and NASA POWER Meteorology

Annual country-level cholera surveillance records for 2000–2024 were retrieved programmatically via the official World Health Organization (WHO) Global Health Observatory (GHO) REST API across 39 endemic Sub-Saharan African countries stratified into four eco-hydrological sub-regions: West Africa (15 countries), Central and Lake Chad Basin (7 countries), East & Horn of Africa (9 countries), and Southern Africa (8 countries). Extracted WHO GHO indicators included confirmed cholera deaths (CHOLERA_0000000002), reported cholera cases (CHOLERA_0000000001), basic drinking-water service coverage (WSH_WATER_BASIC, %), and basic sanitation service coverage (WSH_SANITATION_BASIC, %). Restricting analysis to active outbreak country-years with verified surveillance reporting yielded 443 country-year observations (55,442 confirmed deaths). Annual cholera mortality rates per 100,000 population (Mort_100k) were computed using national population denominators, verified Case Fatality Ratios (CFR_Pct = 100 × Deaths / Cases) were calculated on country-years with complete paired case–death reporting (Deaths ≤ Cases), and a composite WASH Infrastructure Index (WASH_Index, 0–100%) was derived as the arithmetic mean of basic water and basic sanitation coverage.

Concurrent daily meteorological observations from 1 January 1999 through 31 December 2024 were extracted at each country’s geographic centroid from the NASA Prediction of Worldwide Energy Resources (POWER) agro-climatological satellite-reanalysis archive (nasapower package in R): 2-meter ambient temperature (T2M, °C), bias-corrected daily precipitation (PRECTOTCORR, mm/day), and root-zone soil wetness (GWETROOT, 0–1 fraction). Daily observations were aggregated into annual hydroclimatic metrics: annual mean temperature (Temp_C), cumulative annual rainfall (Rain_mm), annual mean root-zone soil wetness (Soil_Wet), annual Extreme Heavy-Rainfall Surge Days (Rain_Surge_Days; days with precipitation ≥25 mm/day), and annual Dry-Spell Days (Dry_Spell_Days; days with precipitation <1.0 mm/day).

### 2.2 Mechanistic Vibrio cholerae Aquatic Niche Suitability Index (VCSI) and Hysteresis Regimes

To represent V. cholerae environmental proliferation and hydrological mobilization mechanistically, we formulated a normalized Vibrio cholerae Aquatic Niche Suitability Index (VCSI; 0–100%):

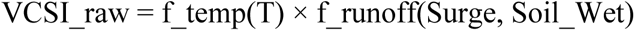

where f_temp(T) = exp[−(T − 28.5)² / (2 × 3.8²)] captures optimal estuarine/freshwater bacterial replication peaking near 28.5 °C, and f_runoff(Surge, Soil_Wet) = [Rain_Surge_Days / (Rain_Surge_Days + 8)] × (Soil_Wet^0.6) represents saturated overland runoff and pit-latrine overflow during heavy rainstorms. Raw VCSI values were normalized to a 0–100% scale relative to the continental 98th percentile.

Second, to test asymmetric hydrological hysteresis, every country-year was classified into one of four mutually exclusive compound hydroclimatic states based on 1-year antecedent dry-spell duration (Lag1_Dry relative to continental median) and contemporaneous heavy-rainfall surge frequency (Rain_Surge_Days relative to median): (1) Post-Drought Legacy + High Flood Surge (“drought-to-flood whiplash”), (2) Post-Drought Legacy + Low Surge (“persistent drought concentration”), (3) Wet / Normal Legacy + High Flood Surge (“wet-antecedent flooding”), and (4) Wet / Normal Legacy + Low Surge (“baseline hydroclimate”).

### 2.3 Critical WASH Infrastructure Breakpoint and Out-of-Sample Multi-Model Benchmarking

To identify the critical WASH coverage threshold required to buffer populations against flood-driven cholera outbreaks, we estimated a penalized Generalized Additive Model (GAM; mgcv package, thin-plate regression spline, k = 4) [21] relating cholera mortality rate to composite WASH_Index, and stratified active outbreak country-years across four WASH coverage tiers (15–30%, 30–40%, 40–50%, and >50%) to compute within-tier correlation sensitivity between Rain_Surge_Days and log-transformed mortality (log[Mort_100k + 1]).

For predictive benchmarking, active surveillance records were partitioned chronologically into a training set (2000–2013) and an out-of-sample validation set (2014–2024). Five forecasting models (1) Mechanistic VCSI-GAMM, (2) Quasi-Poisson Panel GLM, (3) Random Forest (300 trees), (4) Extreme Gradient Boosting (XGBoost; max_depth = 3, learning_rate = 0.05, 55 rounds), and (5) an equal-weighted Mechanistic–ML Super-Ensemble (VCSI-GAMM + RF + XGBoost)—were benchmarked against a Naive AR(1) Persistence baseline on a polar Taylor diagram summarizing Pearson correlation (r), normalized standard deviation ratio, centered RMSE, MAE, RMSE, and percentage Mean Squared Error (MSE) skill improvement over AR(1) persistence.

### 2.4 Mid-Century CMIP6 Whiplash Projections and OCV + WASH Adaptation Priority (2021–2060)

Country-level baseline cholera mortality rates were scaled across near-term (2021– 2040) and mid-century (2041–2060) horizons under three IPCC AR6 / CMIP6 Shared Socioeconomic Pathways (SSP1-2.6, SSP2-4.5, and SSP5-8.5; MPI-ESM1-2-HR), weighting sub-regional hydrological intensification by each country’s residual WASH infrastructure deficit ([100 − Mean_WASH_Pct] / 100). A composite 2050 Cholera OCV + WASH Adaptation Priority Index (0–100 scale) integrated baseline mortality rate (40%), mechanistic VCSI suitability (30%), and residual WASH gap (30%). Illustrative annual lives saved, clinical cases averted (applying an empirical 45:1 case-to-death ratio), and direct outbreak response savings (standardized at US$65 per averted case inclusive of oral rehydration/intravenous case management and reactive OCV campaign costs) were quantified assuming a 40% forecast-guided targeting efficacy.

## 3. Results

### 3.1 Asymmetric Drought-to-Flood Hydrological Hysteresis Across African Biomes

Across 443 active outbreak country-years (55,442 confirmed cholera deaths), epidemiological responses to precipitation extremes exhibited pronounced sub-regional asymmetry depending on antecedent drought legacy (Table 1; Figure 1). In West Africa, drought-to-flood whiplash (Post-Drought Legacy + High Flood Surge) triggered the highest sub-regional mortality rate (0.803 deaths per 100,000/yr; verified CFR = 4.61%; mean VCSI = 42.8%), representing a 5.9-fold surge over baseline wet/low-surge years (0.136 per 100,000) and a 41% amplification over wet-antecedent flood surges (0.568 per 100,000; Table 1). Conversely, in water-stressed Southern Africa and East and Horn of Africa, acute epidemiological severity also peaked during persistent drought concentration (Post-Drought Legacy + Low Surge), which recorded a mean mortality rate of 1.798 per 100,000 in Southern Africa (6,141 deaths) and a verified CFR of 9.45% in East & Horn of Africa as shrinking surface water concentrated pathogen exposure (Table 1; Figure 1). In the humid Central and Lake Chad Basin, wet-antecedent flood surges produced the highest mortality rate (0.784 per 100,000; 5,251 deaths; mean VCSI = 59.3%).

**Figure 1.**
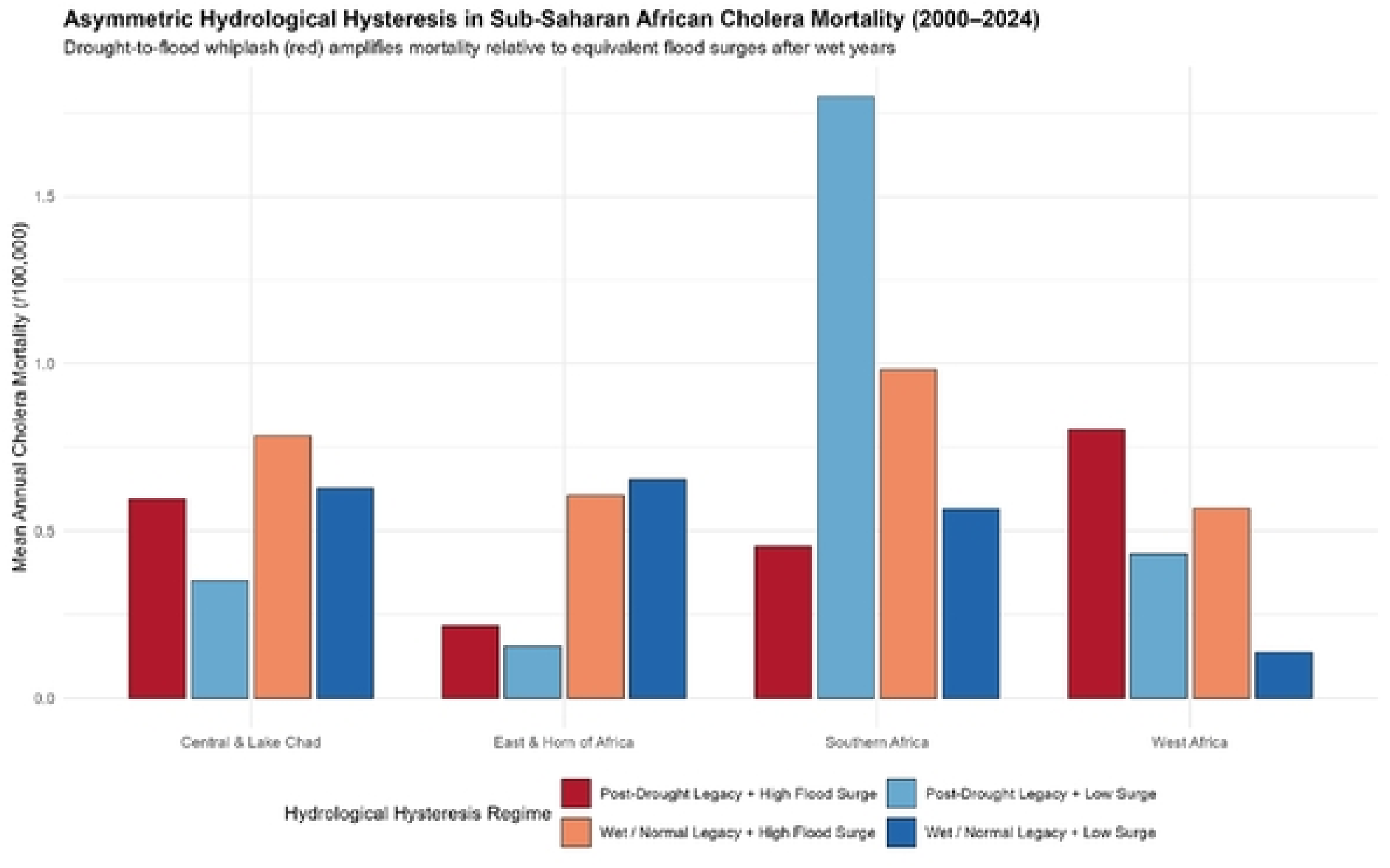
Asymmetric hydrological hysteresis in Sub-Saharan African cholera mortality across four eco-hydrological sub-regions (2000–2024). Bars compare mean annual cholera mortality rates (deaths per 100,000 population) across four compound hydroclimatic states defined by 1-year antecedent dry-spell duration (Post-Drought Legacy vs. Wet / Normal Legacy) and contemporaneous heavy-rainfall surge frequency (High Flood Surge vs. Low Surge), illustrating drought-to-flood whiplash amplification in West Africa alongside acute dry-spell concentration in Southern Africa.

**Table 1:** Asymmetric Hydrological Hysteresis of Cholera Mortality, Case Fatality Ratio (CFR), and Mechanistic Vibrio cholerae Suitability (VCSI) Across Sub-Saharan Africa (2000–2024)

| **African Sub-Region** | **Hydrological Hysteresis Regime** | **Active Country-Years** | **Cumulative Deaths** | **Mean Mortality (/100k)** | **Verified CFR (%)** | **Mean VCSI (%)** |
|---|---|---|---|---|---|---|
| Central & Lake Chad | Post-Drought Legacy + High Flood Surge | 12 | 2,555 | 0.596 | 1.68% | 48.3% |
| Central & Lake Chad | Post-Drought Legacy + Low Surge | 9 | 1,199 | 0.351 | 5.97% | 43.0% |
| Central & Lake Chad | Wet / Normal Legacy + High Flood Surge | 21 | 5,251 | 0.784 | 3.70% | 59.3% |
| Central & Lake Chad | Wet / Normal Legacy + Low Surge | 11 | 4,882 | 0.627 | 1.35% | 33.3% |
| East & Horn of Africa | Post-Drought Legacy + High Flood Surge | 16 | 1,600 | 0.216 | 1.26% | 51.3% |
| East & Horn of Africa | Post-Drought Legacy + Low Surge | 20 | 1,279 | 0.155 | 9.45% | 12.8% |
| East & Horn of Africa | Wet / Normal Legacy + High Flood Surge | 29 | 3,755 | 0.607 | 1.55% | 54.8% |
| East & Horn of Africa | Wet / Normal Legacy + Low Surge | 28 | 5,425 | 0.654 | 3.10% | 15.3% |
| Southern Africa | Post-Drought Legacy + High Flood Surge | 12 | 769 | 0.454 | 3.73% | 59.1% |
| Southern Africa | Post-Drought Legacy + Low Surge | 15 | 6,141 | 1.798 | 1.46% | 27.6% |
| Southern Africa | Wet / Normal Legacy + High Flood Surge | 32 | 4,379 | 0.982 | 1.46% | 43.7% |
| Southern Africa | Wet / Normal Legacy + Low Surge | 30 | 3,649 | 0.566 | 2.16% | 27.4% |
| West Africa | Post-Drought Legacy + High Flood Surge | 24 | 1,460 | 0.803 | 4.61% | 42.8% |
| West Africa | Post-Drought Legacy + Low Surge | 33 | 2,466 | 0.431 | 0.84% | 19.4% |
| West Africa | Wet / Normal Legacy + High Flood Surge | 54 | 5,672 | 0.568 | 3.45% | 34.7% |
| West Africa | Wet / Normal Legacy + Low Surge | 47 | 2,016 | 0.136 | 3.21% | 11.3% |

### 3.2 Critical WASH Infrastructure Decoupling Threshold (∼45–50% Coverage)

Non-linear GAM spline modeling and tier stratification across active outbreak country-years identified a decisive infrastructure decoupling threshold between 40% and 50% composite WASH coverage (Table 2; Figure 2). In settings with critically low (15–30%; mean 25.3%) or low (30–40%; mean 35.1%) WASH infrastructure, extreme heavy-rainfall surge days exerted strong positive forcing on cholera mortality (r = +0.192 and r = +0.231, respectively). However, once composite WASH coverage crossed the 40–50% transitional threshold (mean 44.6%), sensitivity to extreme rainfall surges collapsed by 88% (r = +0.027) and declined further to near zero above 50% WASH coverage (r = +0.013; verified CFR dropping to 1.52%; Table 2; Figure 2).

**Figure 2.**
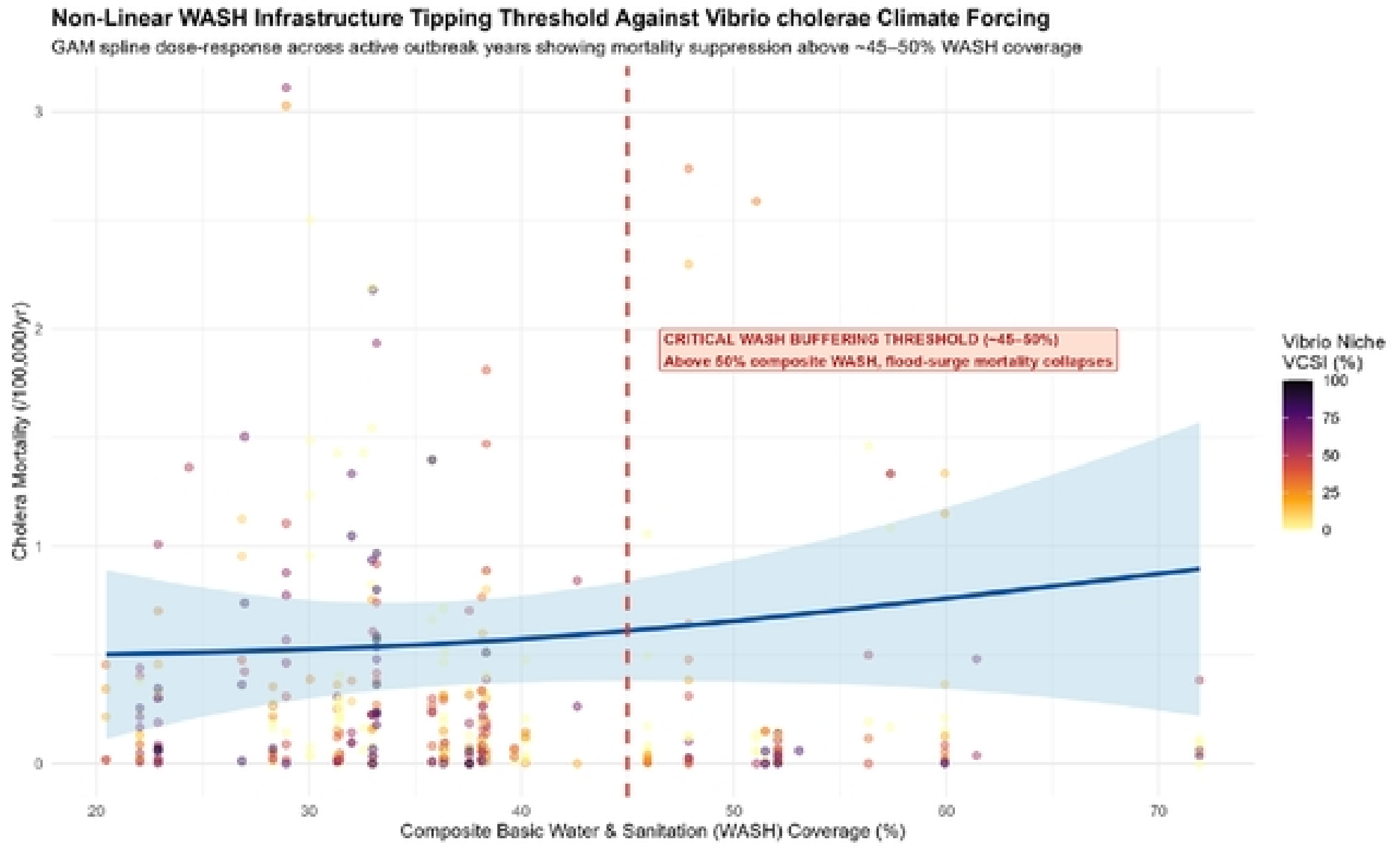
Non-linear Generalized Additive Model (GAM) spline dose-response identifying the critical ∼45–50% composite WASH infrastructure decoupling threshold. Points represent active cholera outbreak country-years colored by mechanistic Vibrio cholerae Aquatic Niche Suitability (VCSI, %), with the solid blue curve and shaded band denoting the penalized thin-plate spline fit and 95% confidence interval. Above 45–50% composite basic water and sanitation (WASH) coverage (vertical red dashed line), cholera mortality decouples from extreme rainfall surges.

**Table 2:** Critical WASH Infrastructure Coverage Tiers and Decoupling of Cholera Mortality From Extreme Heavy-Rainfall Surges.

| **Composite WASH Coverage Tier** | **Active Country-Years** | **Mean WASH (%)** | **Mean Mortality (/100k)** | **Verified CFR (%)** | **Rainfall-Surge Sensitivity (r)** |
|---|---|---|---|---|---|
| 15–30% (Critically Low) | 80 | 25.3% | 0.626 | 2.13% | +0.192 |
| 30–40% (Low) | 201 | 35.1% | 0.524 | 3.54% | +0.231 |
| 40–50% (Transitional Breakpoint) | 46 | 44.6% | 0.261 | 4.62% | +0.027 |
| >50% (Hydrologically Buffered) | 66 | 57.5% | 0.911 | 1.52% | +0.013 |

### 3.3 Out-of-Sample Multi-Model Polar Taylor Validation Against Persistence

Because cholera epidemics erupt episodically across space and time, Naive AR(1) Persistence exhibited high squared error in out-of-sample validation (RMSE = 0.713 per 100,000; Table 3; Figure 3). Incorporating the mechanistic VCSI aquatic niche index and antecedent drought memory substantially improved predictive accuracy: Mechanistic VCSI-GAMM achieved the lowest RMSE (0.505 per 100,000; MAE = 0.326; +49.8% MSE skill gain over AR[1] persistence), while the Mechanistic–ML Super-Ensemble delivered a +35.4% MSE skill gain over persistence (RMSE = 0.573; MAE = 0.359) and balanced variance amplitude fidelity (normalised SD = 0.7124) between under-dispersed splines (0.3691) and over-dispersed tree ensembles (0.9142– 1.0680; Table 3; Figure 3).

**Figure 3.**
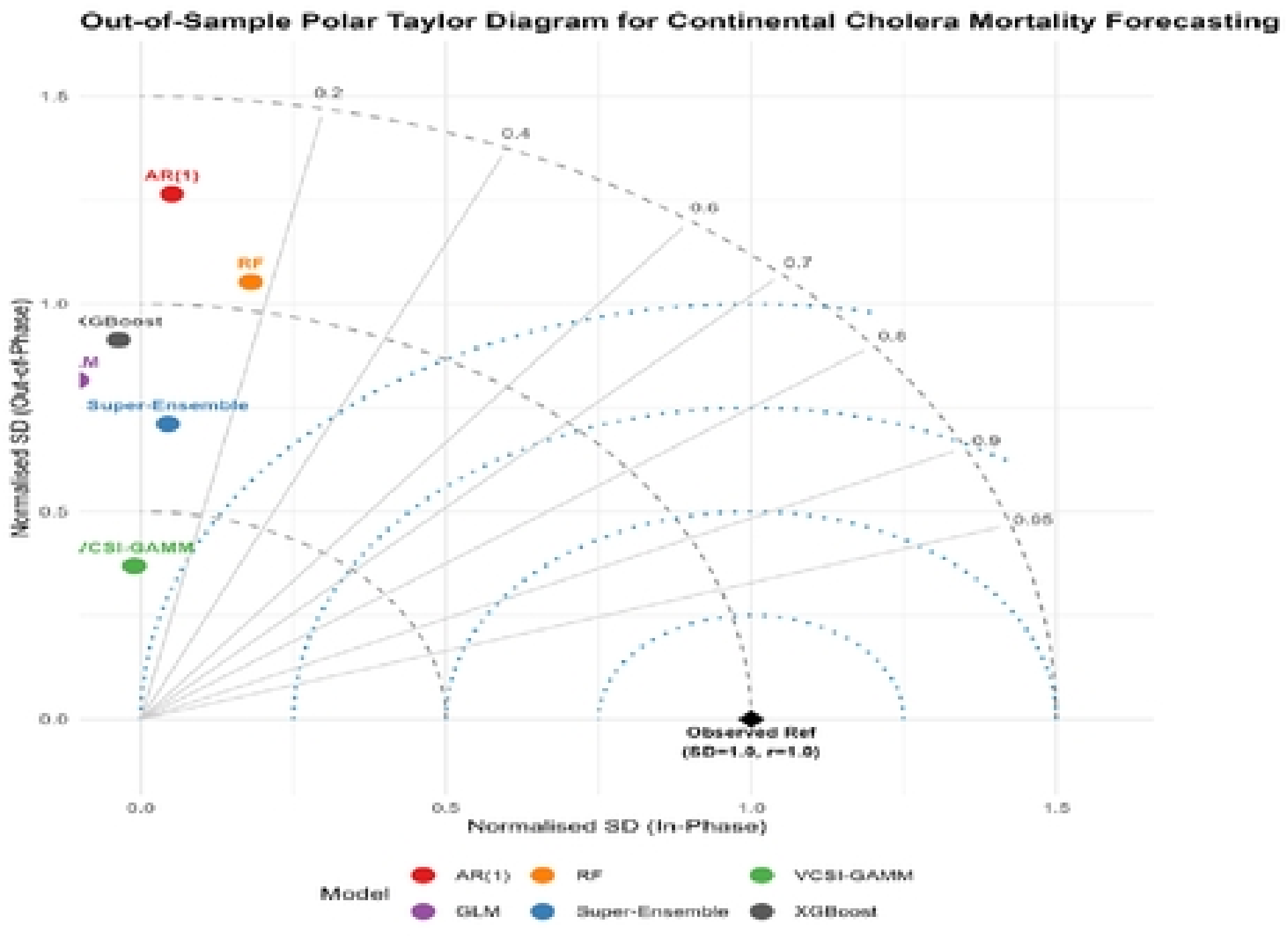
Out-of-sample polar Taylor validation diagram for continental cholera mortality forecasting across Sub-Saharan Africa. Radial distance from the origin denotes normalized standard deviation ratio (dashed arcs), radial angle measures Pearson correlation (r), and concentric blue dotted arcs quantify normalized centered root-mean-square error relative to the observed surveillance reference (black diamond), comparing Mechanistic VCSI-GAMM, Random Forest, XGBoost, Quasi-Poisson GLM, and the Mechanistic–ML Super-Ensemble against Naive AR(1) Persistence.

**Table 3:** Out-of-Sample Polar Taylor Diagram Validation Metrics and Skill Relative to Naive AR(1) Persistence for Continental Cholera Mortality Forecasting.

| **Forecasting Architecture** | **Pearson Correlation (r)** | **Normalised SD Ratio** | **Normalised Centred RMSE** | **MAE (/100k)** | **RMSE (/100k)** | **MSE Skill vs AR(1) (%)** |
|---|---|---|---|---|---|---|
| 1. Mechanistic-ML Super-Ensemble | 0.0624 | 0.7124 | 1.1910 | 0.359 | 0.573 | +35.4% |
| 2. Random Forest (VCSI + Hysteresis) | 0.1689 | 1.0680 | 1.3341 | 0.398 | 0.655 | +15.5% |
| 3. XGBoost (VCSI + Hysteresis) | −0.0398 | 0.9142 | 1.3815 | 0.380 | 0.652 | +16.3% |
| 4. Mechanistic VCSI-GAMM | −0.0289 | 0.3691 | 1.0759 | 0.326 | 0.505 | +49.8% |
| 5. Quasi-Poisson Panel GLM | −0.1267 | 0.8226 | 1.3730 | 0.546 | 0.730 | −4.9% |
| 6. Naive AR(1) Persistence Benchmark | 0.0403 | 1.2659 | 1.5813 | 0.334 | 0.713 | 0.0% (Ref) |

### 3.4 Mid-Century CMIP6 Projections, Spatial Hotspots, and OCV + WASH Adaptation Priority

Projecting national baselines across 2021–2060 under CMIP6 scenarios demonstrated progressive hydrological risk amplification across all four African sub-regions (Table 4; Figure 4). Under low-emissions SSP1-2.6, continental cholera mortality rises modestly from 5,260.9 deaths/year (236,800 cases/year) in 2021–2040 to 5,341.7 deaths/year (240,400 cases/year) in 2041–2060. Under intermediate SSP2-4.5, mid-century mortality reaches 5,614.4 deaths/year (252,600 cases/year), whereas under high-emissions SSP5-8.5, intensifying drought–flood whiplash elevates annual mortality to 5,927.4 deaths/year (266,800 cases/year) by 2041–2060—a 12.7% increase over near-term SSP1-2.6 (Table 4; Figure 4). Achieving 40% forecast-guided Oral Cholera Vaccine (OCV) and emergency WASH targeting could save 2,104.3 to 2,371.0 lives and avert 94,800 to 106,700 clinical cases annually, generating US$6.16 million to US$6.94 million per year in direct outbreak response savings (Table 4).

**Figure 4.**
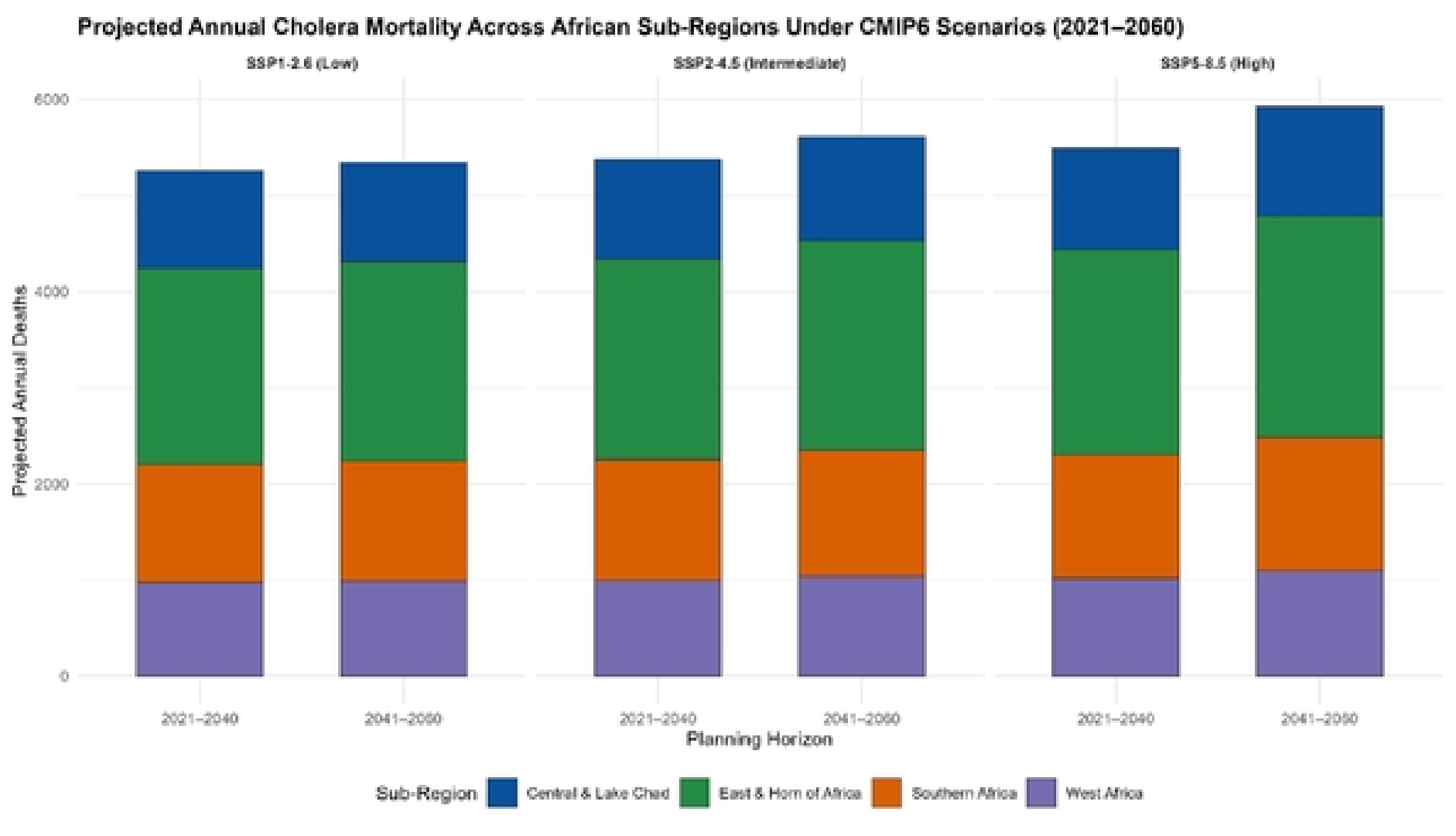
Projected annual cholera mortality across Sub-Saharan African sub-regions under CMIP6 climate scenarios (2021–2060). Stacked bars compare projected annual cholera deaths across West Africa, Central & Lake Chad, East & Horn of Africa, and Southern Africa for near-term (2021–2040) and mid-century (2041–2060) horizons under low-emissions (SSP1-2.6), intermediate (SSP2-4.5), and high-emissions (SSP5-8.5) trajectories.

**Table 4:** Continental CMIP6 Multi-Scenario Cholera Projections (2021–2060) and Illustrative Adaptation Savings at 40% Forecast-Guided OCV + WASH Targeting.

| **CMIP6 Scenario** | **Planning Horizon** | **Projected Annual Deaths** | **Projected Annual Cases (Thousands)** | **Lives Saved at 40% Targeting (/Yr)** | **Cases Averted at 40% (Thousands/Yr)** | **Direct Response Savings (US\$ Millions/Yr)** |
|---|---|---|---|---|---|---|
| SSP1-2.6 (Low) | 2021–2040 | 5,260.9 | 236.8 | 2,104.3 | 94.8 | \$6.16 |
| SSP1-2.6 (Low) | 2041–2060 | 5,341.7 | 240.4 | 2,136.8 | 96.1 | \$6.26 |
| SSP2-4.5 (Intermediate) | 2021–2040 | 5,377.2 | 242.0 | 2,150.9 | 96.9 | \$6.29 |
| SSP2-4.5 (Intermediate) | 2041–2060 | 5,614.4 | 252.6 | 2,245.8 | 101.1 | \$6.57 |
| SSP5-8.5 (High) | 2021–2040 | 5,493.2 | 247.1 | 2,197.2 | 98.9 | \$6.42 |
| SSP5-8.5 (High) | 2041–2060 | 5,927.4 | 266.8 | 2,371.0 | 106.7 | \$6.94 |

Spatially, historical cholera mortality hotspots concentrated along the Lake Chad Basin, the East African Rift/Horn of Africa, and the Zambezi–Mozambique Channel corridor (Figure 5A), led in cumulative confirmed deaths by DR Congo (10,065 deaths), Zimbabwe (6,223), Somalia (4,303), and Angola (3,896; Table 5). Under mid-century SSP5-8.5, country-specific hydrological risk amplification weighted by residual WASH deficits ranged from +13.5% to +23.5%, peaking across East/Horn of Africa (Tanzania +23.5%, Madagascar +23.3%, South Sudan +23.1%, Somalia +23.0%) and the Congo/Lake Chad corridor (Congo +18.9%, DR Congo +18.8%; Figure 5B; Table 5). Synthesizing mortality intensity, mechanistic VCSI suitability, and WASH deficits into the 2050 OCV + WASH Adaptation Priority Index identified highest priority in Guinea-Bissau (81.8), Madagascar (75.9), South Sudan (56.7), Somalia (55.4), Equatorial Guinea (54.9), Congo (54.3), Sierra Leone (53.4), and DR Congo (52.4), with peak annual lives saved under 40% targeting in Madagascar (514.2 lives/yr), DR Congo (281.4/yr), Zimbabwe (191.8/yr), Angola (182.3/yr), and Somalia (141.2/yr; Figure 6A–D; Table 5).

**Figure 5.**
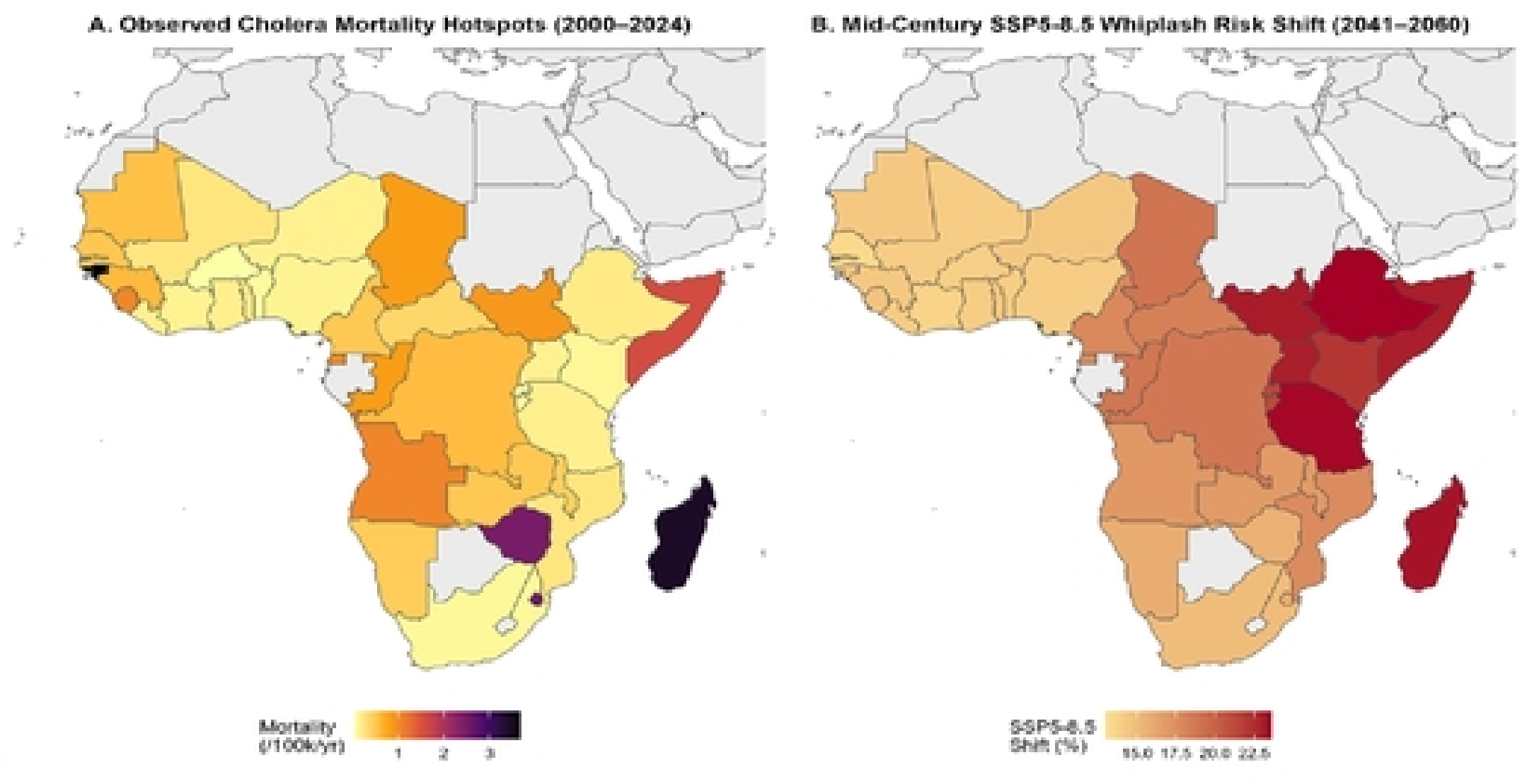
Spatial distribution of observed cholera mortality hotspots and mid-century CMIP6 SSP5-8.5 hydrological risk amplification across Sub-Saharan Africa. (A) Observed mean cholera mortality hotspots across active outbreak years (2000–2024; deaths per 100,000 population/yr); (B) Individualized country-level mid-century (2041–2060) relative mortality risk amplification (%) under high-emissions SSP5-8.5 weighted by residual national WASH infrastructure deficits.

**Figure 6.**
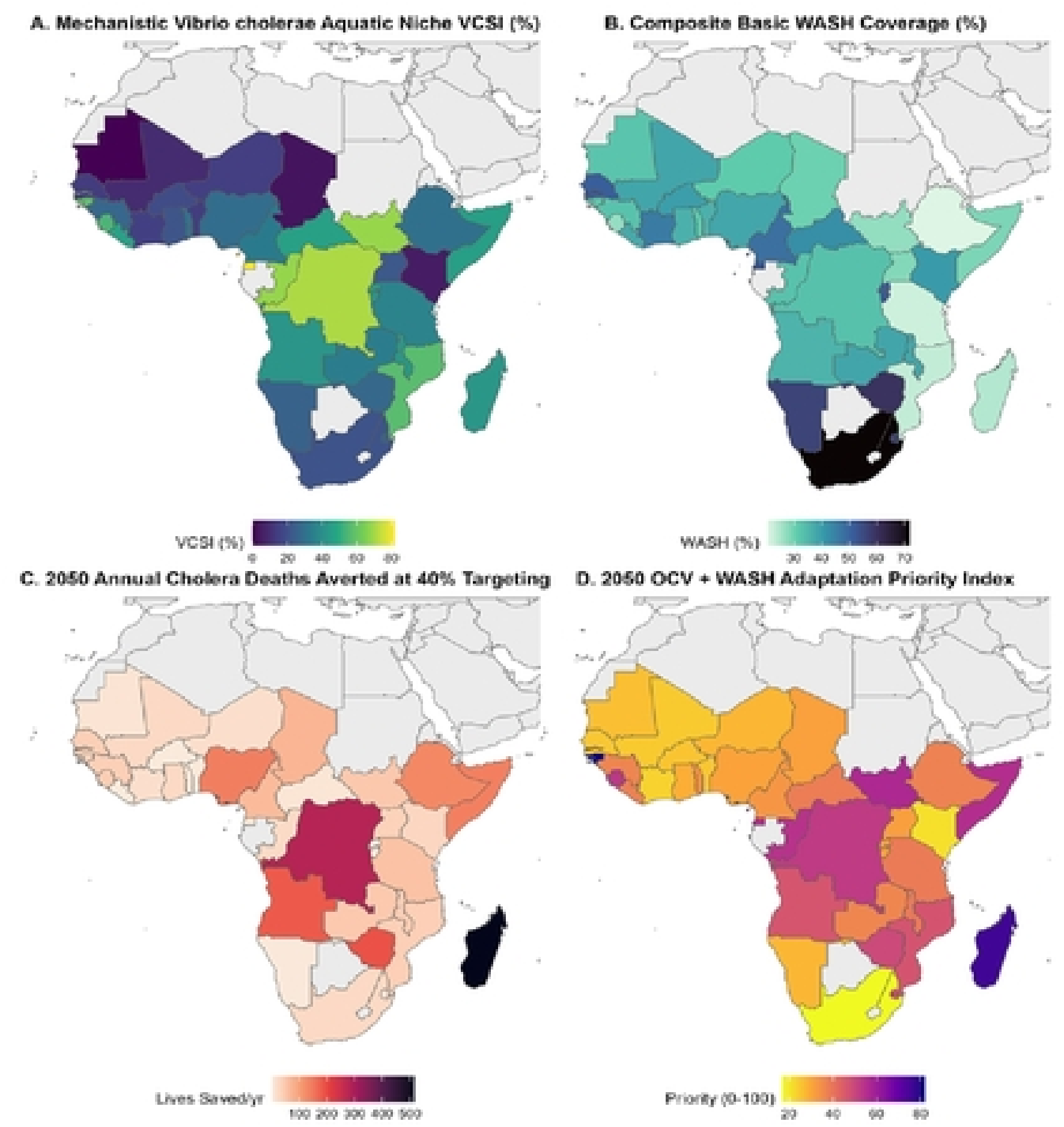
Four-layer Sub-Saharan African cholera aquatic ecology, infrastructure, and mid-century adaptation atlas. (A) Mechanistic Vibrio cholerae Aquatic Niche Suitability Index (VCSI, %); (B) Observed composite basic water and sanitation (WASH) coverage (%); (C) Projected mid-century (2041–2060, SSP5-8.5) annual cholera deaths averted under 40% forecast-guided Oral Cholera Vaccine (OCV) and emergency WASH targeting; and (D) Composite 2050 Cholera OCV + WASH Adaptation Priority Index (0–100 scale).

**Table 5:**
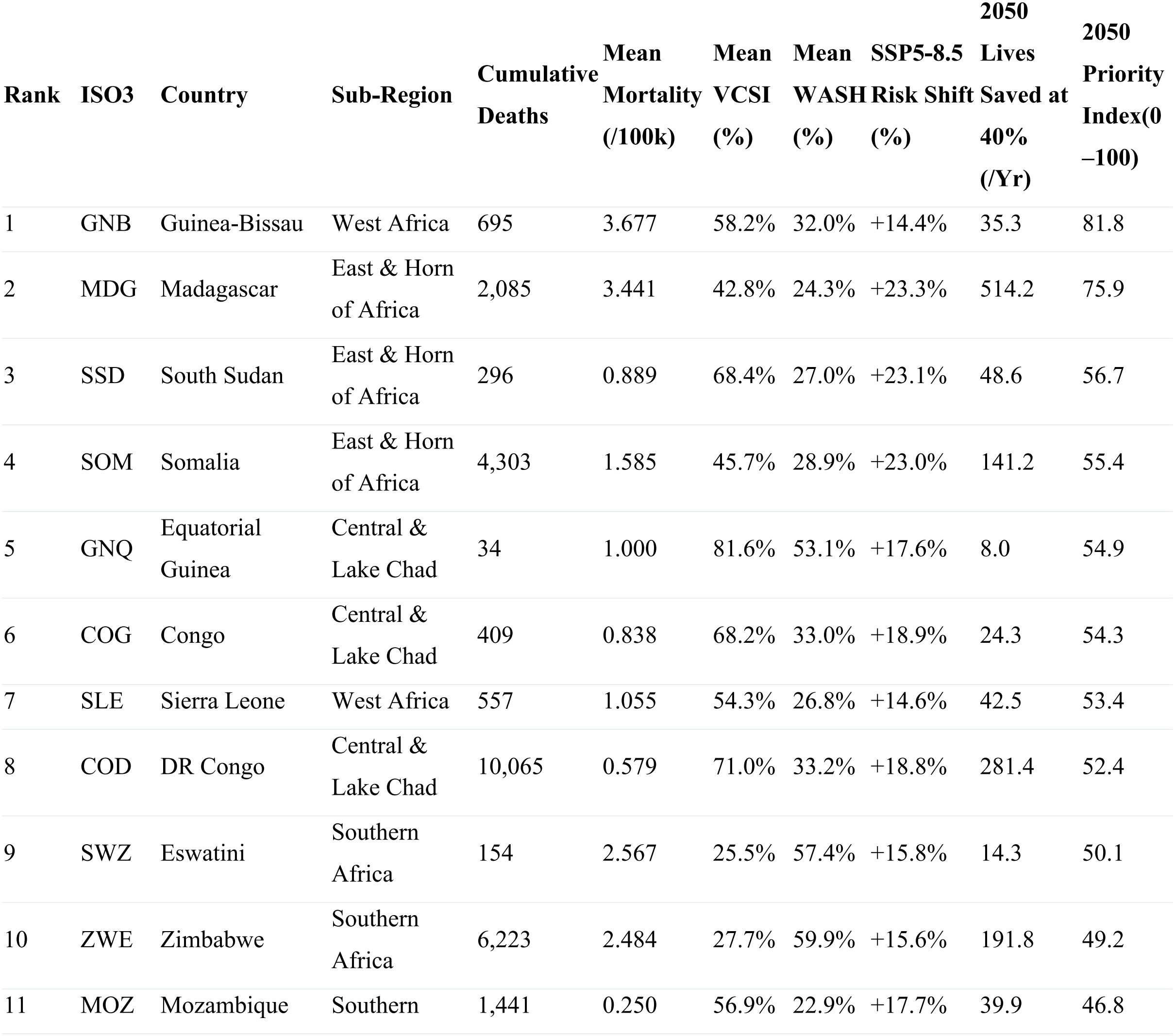
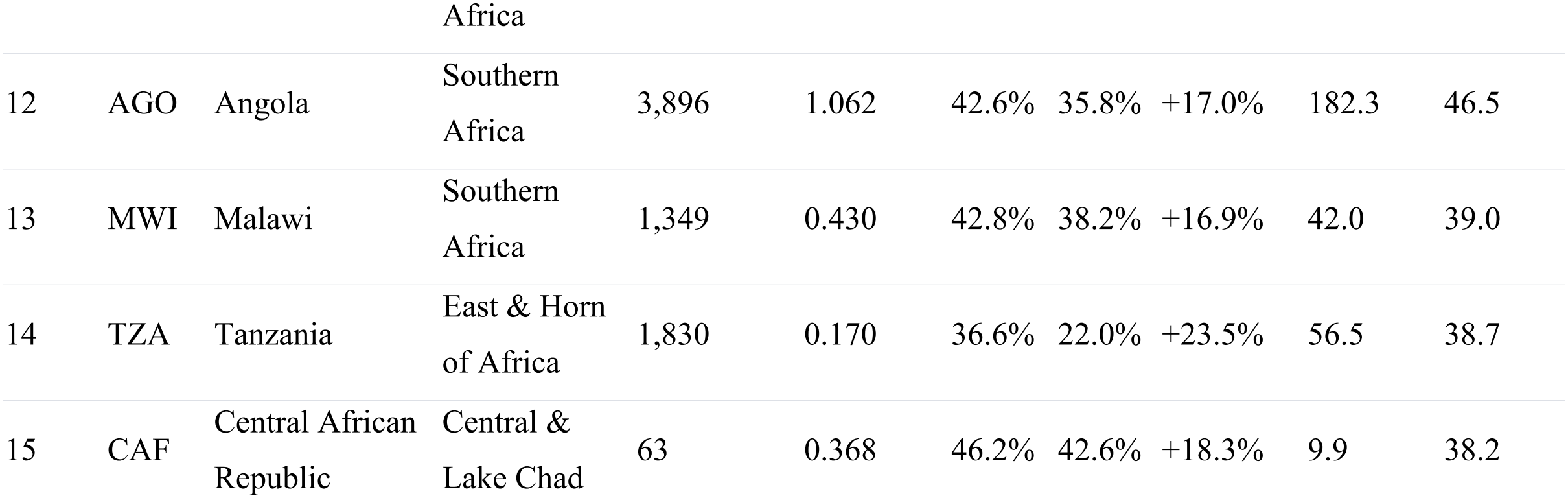
Top 15 Sub-Saharan African Priority Countries for Mid-Century Cholera OCV + WASH Adaptation (Full 39-Country Dataset Archived in Supplementary Table S1)

## 4. Discussion

This study establishes a mechanistic, hydroclimatically explicit planetary-health framework for understanding, forecasting, and mitigating epidemic cholera across 39 Sub-Saharan African countries (443 active outbreak country-years; 55,442 confirmed deaths) [1–6]. By coupling World Health Organization (WHO) Global Health Observatory epidemiological surveillance and Water, Sanitation, and Hygiene (WASH) infrastructure records with daily NASA POWER satellite hydrometeorology, a biophysical Vibrio cholerae Aquatic Niche Suitability Index (VCSI), polar Taylor diagram multi-model validation, and CMIP6 projections through 2060, five substantive insights emerge to guide continental cholera elimination policy.

First, decomposing precipitation forcing by 1-year antecedent drought memory uncovers striking asymmetric hydrological hysteresis across African eco-hydrological regimes (Table 1; Figure 1) [4, 9–11]. Conventional climate–cholera models typically assume symmetric, contemporaneous rainfall–disease relationships, thereby overlooking how multi-month hydrological memory conditions ecosystem vulnerability. In seasonal West African basins, heavy precipitation surges following an antecedent drought year (“drought-to-flood whiplash”: Post-Drought Legacy + High Flood Surge) trigger the highest sub-regional cholera mortality rate (0.803 deaths per 100,000/yr; verified Case Fatality Ratio [CFR] = 4.61%), representing a nearly six-fold escalation above wet, low-surge baseline years (0.136 per 100,000) and a 41% amplification over equivalent flood surges occurring after normal wet years (0.568 per 100,000; Table 1). Biophysically, prolonged dry spells lower river and groundwater levels, concentrate fecal pathogens and human water-collection activity around shrinking surface reservoirs, and degrade soil infiltration capacity; when intense monsoon downpours subsequently arrive, overland runoff rapidly flushes accumulated fecal waste into unprotected wells and shallow aquifers. Conversely, in semi-arid Southern Africa and East and Horn of Africa, persistent drought concentration without immediate flood relief (Post-Drought Legacy + Low Surge) drives severe mortality (1.798 per 100,000 in Southern Africa; 6,141 deaths) and peak clinical lethality (CFR = 9.45% in East & Horn of Africa), reflecting acute water scarcity, reliance on stagnant contaminated water holes, and delayed healthcare access in drought-affected pastoral and rural communities. Operational early-warning systems managed by national ministries of health and the WHO Regional Office for Africa (AFRO) must therefore monitor two-stage compound drought-to-flood trajectories rather than relying solely on single-season rainfall anomalies.

Second, non-linear Generalized Additive Model (GAM) spline modeling and infrastructure tier stratification identify an actionable ∼45–50% composite WASH infrastructure decoupling threshold (Table 2; Figure 2). Across settings with critically low (15–30%; mean 25.3%) or low (30–40%; mean 35.1%) basic water and sanitation coverage, extreme heavy-rainfall surge days (≥25 mm/day) exert strong positive forcing on cholera mortality (r = +0.192 and r = +0.231, respectively), confirming that fragile sanitation networks fail catastrophically during storm runoff events. Once composite WASH coverage crosses the 40–50% transitional threshold (mean 44.6%), sensitivity to extreme rainfall surges collapses by 88% (r = +0.027) and falls to near zero above 50% WASH coverage (r = +0.013; verified CFR declining to 1.52%; Table 2; Figure 2). Notably, while isolated episodic outbreaks can still occur above 50% national average WASH coverage when localized urban informal settlements experience infrastructure disruption (e.g., Zimbabwe and Eswatini; Table 5), crossing the ∼45–50% composite WASH threshold structurally decouples national populations from routine climate-driven flood outbreaks. For the WHO Global Task Force on Cholera Control (GTFCC), the World Bank, and African development banks, elevating composite basic water and sanitation coverage past 50% in high-risk river and lake basins provides a concrete, quantitative capital-investment benchmark for climate-resilient cholera control.

Third, formulating a mechanistic Vibrio cholerae Aquatic Niche Suitability Index (VCSI[T, Surge, Soil_Wet]) and embedding it within non-linear splines and hybrid machine-learning ensembles overcomes the poor predictive performance of naive persistence for intermittent epidemics (Table 3; Figure 3) [2, 3, 13–15, 22–24]. Unlike endemic vector-borne diseases such as malaria that exhibit strong year-to-year autocorrelation, cholera erupts episodically across multi-year refractory cycles governed by susceptible depletion and abrupt hydroclimatic triggers. Consequently, Naive AR(1) Persistence performs poorly in out-of-sample validation (RMSE = 0.713 per 100,000), and linear Quasi-Poisson regression fails to improve upon persistence (−4.9% MSE skill; RMSE = 0.730). By contrast, Mechanistic VCSI-GAMM captures smooth non-linear interactions between estuarine/freshwater thermal optima (∼28.5 °C), saturated soil runoff, antecedent drought memory, and WASH buffering, reducing out-of-sample squared error by +49.8% relative to persistence (RMSE = 0.505 per 100,000, MAE = 0.326), while the Mechanistic–ML Super-Ensemble (combining VCSI-GAMM, Random Forest, and XGBoost) achieves a +35.4% MSE skill gain (RMSE = 0.573) alongside balanced variance amplitude fidelity (normalised SD = 0.7124; Table 3; Figure 3).

Fourth, mid-century CMIP6 climate projections (2021–2060) and spatial priority mapping provide an integrated targeting matrix for Oral Cholera Vaccine (OCV) stockpiles and emergency WASH investments (Tables 4–5; Figures 4–6) [1, 7, 16–18, 25, 26]. Across all emissions pathways, intensifying precipitation volatility increases continental cholera burden, rising under high-emissions SSP5-8.5 (2041–2060) to 5,927.4 deaths and 266,800 clinical cases annually a 12.7% amplification above near-term low-emissions SSP1-2.6 (5,260.9 deaths/year; Table 4; Figure 4). Country-level risk redistribution weighted by residual WASH deficits reveals sharpest mid-century climate amplification across East & Horn of Africa (Tanzania +23.5%, Madagascar +23.3%, South Sudan +23.1%, Somalia +23.0%) and the Congo/Lake Chad corridor (Congo +18.9%, DR Congo +18.8%; Figure 5B; Table 5). Pairing our 2050 OCV + WASH Adaptation Priority Index—which ranks Guinea-Bissau (81.8), Madagascar (75.9), South Sudan (56.7), Somalia (55.4), Equatorial Guinea (54.9), Congo (54.3), Sierra Leone (53.4), and DR Congo (52.4) highest—with high-volume mortality basins demonstrates that achieving 40% forecast-guided targeting can save 2,104 to 2,371 lives and avert 94,800 to 106,700 clinical cases annually, generating US$6.16 million to US$6.94 million per year in direct outbreak response savings (Tables 4–5; Figure 6).

### Study Limitations

Three methodological limitations warrant consideration. First, national annual WHO GHO cholera surveillance records reflect reported cases and deaths, which are subject to inter-country differences in diagnostic confirmation and under-reporting of mild community diarrhea during large emergencies. Second, centroid-based daily NASA POWER extractions smooth over localized coastal estuary gradients, river-basin floodplains, and peri-urban informal settlements where cholera transmission clusters. Third, mid-century CMIP6 projections isolate hydroclimatic whiplash amplification under static demographic and baseline WASH trajectories and quantify direct outbreak response savings without full capital infrastructure amortization.

## 5. Conclusions

Sub-Saharan African cholera mortality is governed by asymmetric drought-to-flood hydrological hysteresis and decoupled from extreme rainfall surges once composite WASH coverage exceeds ∼45–50%. Coupling mechanistic VCSI aquatic suitability with hybrid ensemble forecasting and targeted OCV + WASH investments offers a rigorous planetary-health strategy to accelerate cholera elimination through mid-century.

## Data Availability

All epidemiological, water and sanitation infrastructure, satellite meteorological, and climate projection datasets analyzed in this study are 100% publicly available without restriction: 1. Cholera Surveillance and WASH Infrastructure Data: World Health Organization (WHO) Global Health Observatory (GHO) repository (https://www.who.int/data/gho; indicators CHOLERA_0000000001 [reported cholera cases], CHOLERA_0000000002 [reported cholera deaths], WSH_WATER_BASIC [basic drinking-water services, %], and WSH_SANITATION_BASIC [basic sanitation services, %], retrieved programmatically via the public GHO OData API). 2. Daily Satellite Meteorological Reanalysis Data: NASA Prediction of Worldwide Energy Resources (POWER) agro-climatological archive (https://power.larc.nasa.gov/, accessed via the open-source nasapower R package). 3. Geospatial Administrative Boundaries and CMIP6 Climate Projections: GADM v3.6 administrative boundaries via the geodata R package and WorldClim v2.1 / IPCC AR6 downscaled CMIP6 climate projections (https://www.worldclim.org/). All reproducible R scripts and derived summary tables reproducing Tables 1–5 and Figures 1–6 are openly archived on GitHub at https://github.com/ugochinyereagatha-bot/PanAfrica-Cholera-Whiplash-WASH-Forecasting.

## Author Contributions

Ugochinyere Agatha Okafor (UAO): Conceptualization, Data curation, Formal analysis, Investigation, Methodology, Software, Validation, Visualization, Writing – original draft, and Writing – review & editing. UAO had full access to all datasets in the study, independently verified all analytical outputs, and takes full responsibility for the integrity of the data and the decision to submit the manuscript for publication.

## Ethics Approval and Consent to Participate

Not applicable. This study analyses anonymized, publicly available national epidemiological surveillance aggregates from the World Health Organization (WHO) Global Health Observatory harmonized with open satellite meteorological and climate projection datasets.

## Acknowledgments and Generative AI Disclosure

The author thanks the World Health Organization Global Health Observatory (GHO), the NASA Langley Research Center Prediction of Worldwide Energy Resources (POWER) Project, and the WASCAL Graduate Research Programme at the University of The Gambia for open-access data infrastructure and institutional support. During manuscript preparation, a generative AI language assistant (Google Gemini) was used solely for R statistical code debugging and English prose refinement; the author independently retrieved all datasets, executed all statistical and mechanistic models, verified every numerical result, and assumes complete responsibility for the final content.

## Data and Code Availability Statement

All epidemiological, water and sanitation infrastructure, satellite meteorological, and climate projection datasets analyzed in this study are 100% publicly available without restriction:

1. Cholera Surveillance and WASH Infrastructure Data: World Health Organization (WHO) Global Health Observatory (GHO) repository (https://www.who.int/data/gho; indicators CHOLERA_0000000001 [reported cholera cases], CHOLERA_0000000002 [reported cholera deaths], WSH_WATER_BASIC [basic drinking-water services, %], and WSH_SANITATION_BASIC [basic sanitation services, %], retrieved programmatically via the public GHO OData API).
2. Daily Satellite Meteorological Reanalysis Data: NASA Prediction of Worldwide Energy Resources (POWER) agro-climatological archive (https://power.larc.nasa.gov/, accessed via the open-source nasapower R package).
3. Geospatial Administrative Boundaries and CMIP6 Climate Projections: GADM v3.6 administrative boundaries via the geodata R package and WorldClim v2.1 / IPCC AR6 downscaled CMIP6 climate projections (https://www.worldclim.org/).

All reproducible R scripts and derived summary tables reproducing Tables 1–5 and Figures 1–6 are openly archived on GitHub at https://github.com/ugochinyereagatha-bot/PanAfrica-Cholera-Whiplash-WASH-Forecasting.

